# Genome-wide meta-analysis of syncope in over two million individuals implicates cardiovascular, sleep and neuropsychiatric pathways

**DOI:** 10.64898/2026.12.18.26370828

**Authors:** Francesca Minnai, Hele Haapaniemi, Sonja Huhdanpää, Reyhane Eghtedarian, Lea Urpa, Jesse Valliere, Yizhou Hu, FinnGen, Estonian Biobank Research Team, Richa Saxena, Martin Broberg, Satu Strausz, Markus Ramste, Erik Abner, Hanna M. Ollila

**Author notes:** Correspondence to Hanna M Ollila. List of FinnGen investigators is available as part of the supplementary information. FinnGen. Estonian Genome Center, Institute of Genomics, University of Tartu, Tartu, Estonia. List of Estonian Biobank Research Team is available as part of the supplementary information., Estonian Biobank.

## Abstract

Syncope (fainting) is a transient loss of consciousness caused by reduced cerebral perfusion, typically owing to vasodilation of neural or cardiovascular origin. Syncope can cause severe injuries and impairs everyday health and wellbeing through anxiety and fear of falling. To characterize the genetic architecture of syncope, we performed a genome-wide association study (GWAS) meta-analysis of syncope and collapse across six cohorts comprising 2,096,064 participants (131,474 cases and 1,964,590 controls).

We identified 55 genome-wide significant loci (P < 5 × 10⁻⁸), of which 39 have not been previously reported. Several loci have known associations with neuropsychiatric or sleep traits, including *ZNF804A* (*P* = 7.93 × 10⁻⁷⁴), *PAX8 (P =* 1.25 × 10⁻⁸) and *SPATA17* (P *=* 1.33 × 10⁻¹¹), and data from the Human Protein Atlas showed that *ZNF804A* is preferentially expressed in the central nervous system. Other loci, including *ANKFN1* (P = 4.13 × 10⁻⁴⁵) and *MCTP2* (P = 2.42 × 10⁻¹⁷), have known cardiovascular associations, consistent with a strong genetic correlation between syncope and hypotension (P_Bon_ = 7.12 × 10⁻⁷, rg = 0.67).

These findings reveal a complex genetic architecture of syncope that is shared with sleep, neuropsychiatric and cardiovascular traits.

## Introduction

Syncope is a transient loss of consciousness caused by temporary cerebral hypoperfusion and affects approximately 35% of individuals at least once in their lifetime^1^. It is clinically heterogeneous, and its underlying mechanisms are broadly classified as neurally mediated syncope (NMS), orthostatic hypotension (OH) or cardiac syncope.

NMS, the most common form, results from an abnormal autonomic reflex that causes sudden bradycardia, vasodilation or both^2^. Its subtypes include vasovagal syncope, which is typically triggered by emotional stress, pain or prolonged standing, and carotid sinus syncope, which is triggered by pressure on the carotid sinus (for example, during head movements or from a tight collar). OH results from impaired autonomic control of blood pressure on standing and often accompanies neurodegenerative disease, diabetes, dehydration or medication use (for example, antihypertensives or diuretics)^3^. Cardiac syncope arises from structural or electrical cardiac abnormalities, including arrhythmias and cardiomyopathies, and from pulmonary embolism^4^.

Twin and family studies indicate that syncope is heritable: the risk of syncope increases with genetic relatedness to an affected relative (twins: odds ratio (OR) = 2.39, 95% confidence interval (CI) 1.61–3.53; siblings: OR = 1.81, 95% CI 1.71–1.91; half-siblings: OR = 1.28, 95% CI 1.20–1.37; cousins: OR = 1.13, 95% CI 1.10–1.17)^5^.

Because syncope is clinically heterogeneous, large meta-analyses are needed to gain the statistical power to identify robust genetic associations and to clarify the underlying biology. Genome-wide association studies (GWAS) have begun to identify susceptibility loci for syncope. Hadji-Turdeghal et al. identified a risk locus at chromosome 2q32.1 near *ZNF804A*, with functional annotation suggesting regulatory effects on *ZNF804A*, a gene implicated in autonomic regulation^6^. More recently, Aegisdottir et al. performed a GWAS meta-analysis of 946,861 individuals from three European cohorts (deCODE Genetics, UK Biobank and the Copenhagen Hospital Biobank Cardiovascular Study/Danish Blood Donor Study), which replicated the *ZNF804A* association, identified 17 additional loci and estimated the SNP heritability of syncope at 9%. Genes at these loci are involved in autonomic nervous system regulation, vascular function and blood pressure control, underscoring the polygenic nature of syncope^7^.

The growth of large biobanks and cohort studies now makes it possible to study the genetic architecture of syncope in much larger samples and to clarify its biological mechanisms, clinical correlates and comorbidities. Here, we performed a GWAS meta-analysis of syncope that combined earlier meta-analysis results with additional data from FinnGen, the Million Veteran Program (MVP) and the Estonian Biobank, to identify the genes and variants that contribute to syncope and to characterize its comorbidities. We further examined the contributions of autonomic regulation, vascular control, neuropsychiatric traits and sleep to the aetiology of syncope.

## Results

### Meta-analysis identifies 55 loci associated with syncope

We performed a meta-analysis of GWAS summary statistics from six cohorts of European ancestry, comprising 2,096,064 individuals and 7,593,933 variants that passed quality control (**Table 1**). We identified 55 genomic risk loci containing 5,075 genome-wide significant variants (P < 5 × 10⁻⁸). Of these loci, 16 have been previously reported for syncope and collapse and 39 have not been previously reported (**Figure 1**, **Table 2** and **Table S1)**. Genomic inflation was assessed calculating λ_GC_ = 1.27 across 7,593,933 variants (n. cases = 131,474; n. controls = 1,964,590). When standardized to an effective sample size of 1000, λ_1000_=1.001, confirming that the observed inflation is consistent with a genuine polygenic signal rather than population stratification.

**Figure 1.**
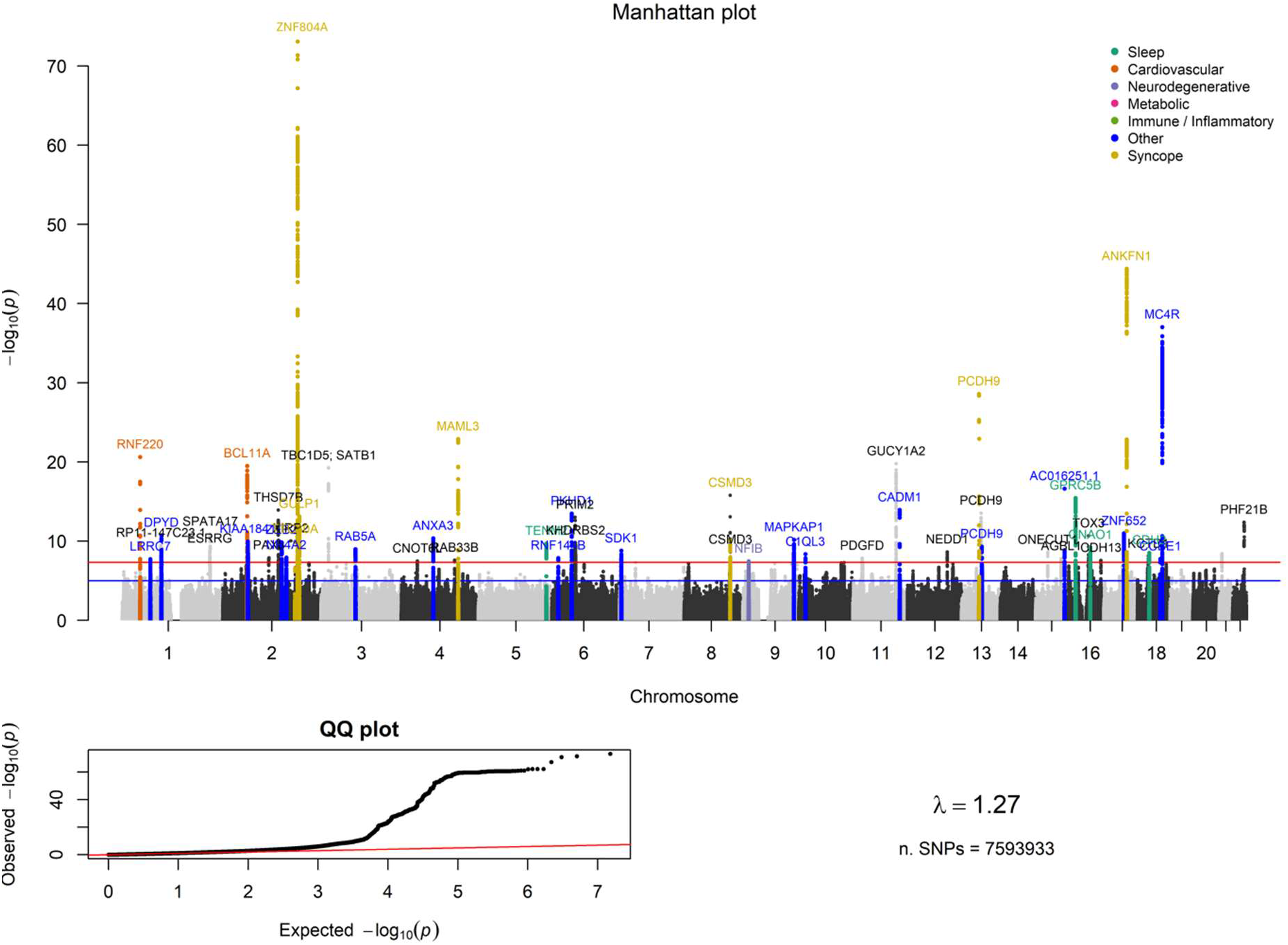
Genome-wide association results for syncope and collapse. Manhattan plot of the meta-analysis showing 55 genome-wide significant loci across the autosomes. The x axis shows chromosomal position and the y axis shows −log10(P) for each variant; the red dashed line indicates the genome-wide significance threshold (P = 5 × 10⁻⁸). Colors in the legend (top right) indicate the trait categories previously associated with the lead variants in the GWAS Catalog: sleep, cardiovascular, neurodegenerative, metabolic, immune/inflammatory or other. Gold indicates loci previously associated with syncope and collapse, and new syncope loci with no reported association with other GWAS Catalog traits. Bottom, quantile–quantile plot of observed versus expected −log10(P); λ, genomic inflation factor.

**Table 1.** Cohorts included in the meta-analysis.

| **Cohort** | **Code** | **N. cases** | **N. controls** | **N** |
|---|---|---|---|---|
| Syncope meta-analysis<sup>a</sup> | R55 (ICD-10) | 56,071 | 890,790 | 946,861 |
| VA Million Veteran Program | Phe_788 | 35,325 | 388,587 | 423,912 |
| FinnGen | R55; A06 (ICD-10, ICPC) | 29,093 | 491,033 | 520,126 |
| Estonian Biobank | R55 (ICD-10) | 10,985 | 194,180 | 205,165 |
| Total |  | 131,474 | 1,964,590 | 2,096,064 |

a PMID: 37225886

**Table 2.** Lead variants at the 55 loci associated with syncope and collapse. The 16 previously reported loci are shown in bold, alongside the corresponding results from Aegisdottir et al.; the remaining 39 loci have not been previously reported. EA, effect allele; OA, other allele; EAF, effect allele frequency; OR, odds ratio.

| **STUDY** | **rsID** | **Nearest GENE** | **EA/OA** | **EAF** | **OR** | **P-value** |
|---|---|---|---|---|---|---|
| ***This study*** | **rs12465214** | ***ZNF804A*** | **A/C** | **49%** | **0.92** | **7.928 ×10<sup>-74</sup>** |
| ***Aegisdottir et al*** | **rs12465214** | ***ZNF804A*** | **C/A** | **49%** | **1.10** | **3.6×10<sup>−49</sup>** |
| ***This study*** | **rs1548811** | ***ANKFN1*** | **G/A** | **68%** | **0.94** | **4.133 ×10<sup>-45</sup>** |
| ***Aegisdottir et al*** | **rs1431318** | ***ANKFN1*** | **A/G** | **37%** | **1.07** | **5.9×10<sup>−26</sup>** |
| ***This study*** | **rs12961750** | ***MC4R*** | **T/G** | **52%** | **0.94** | **9.359 ×10<sup>-38</sup>** |
| **Aegisdottir et al** | **rs4522506** | ***MC4R*** | **C/T** | **51%** | **1.07** | **7.4×10<sup>−22</sup>** |
| ***This study*** | **rs9598328** | ***PCDH9*** | **A/C** | **22%** | **1.06** | **2.556 ×10<sup>-29</sup>** |
| ***Aegisdottir et al*** | **rs9598328** | ***PCDH20*** | **A/C** | **24%** | **1.08** | **1.4×10<sup>−24</sup>** |
| **This study** | **rs10027044** | ***MAML3*** | **A/G** | **58%** | **1.05** | **1.24x10<sup>-23</sup>** |
| ***Aegisdottir et al*** | **rs10027044** | ***MAML3*** | **A/G** | **61%** | **1.06** | **3.5x10<sup>-15</sup>** |
| **This study** | **rs272564** | ***RNF220*** | **C/A** | **29%** | **1.05** | **2.36x10<sup>-21</sup>** |
| **Aegisdottir et al** | **rs272564** | ***RNF220*** | **C/A** | **27%** | **1.05** | **4.0×10<sup>−12</sup>** |
| ***This study*** | **rs11211914** | ***GUCY1A2*** | **A/G** | **20%** | **0.95** | **1.65 ×10<sup>-20</sup>** |
| **Aegisdottir et al** | **rs7130801** | ***GUCY1A2*** | **C/T** | **84%** | **1.07** | **1.6×10<sup>−15</sup>** |
| ***This study*** | **rs1442874** | ***BCL11A*** | **T/A** | **63%** | **0.96** | **3.12x10<sup>-20</sup>** |
| ***Aegisdottir et al*** | **rs1442874** | ***BCL11A*** | **A/T** | **37%** | **1.05** | **1.0×10<sup>−11</sup>** |
| **This study** | **rs9310552** | ***TBC1D5/SATB1*** | **T/G** | **38%** | **1.04** | **5.737 ×10<sup>-20</sup>** |
| **Aegisdottir et al** | **rs9714119** | ***SATB1*** | **T/C** | **40%** | **1.04** | **1.5×10<sup>−10</sup>** |
| **This study** | **rs12906962** | ***AC016251.1/MCTP2*** | **C/T** | **34%** | **0.96** | **2.419 ×10<sup>-17</sup>** |
| **Aegisdottir et al** | **rs12906962** | ***MCTP2*** | **T/C** | **71%** | **1.05** | **4.1×10<sup>−10</sup>** |
| **This study** | **rs2175484** | ***CSMD3*** | **C/T** | **72%** | **0.96** | **1.69x10<sup>-13</sup>** |
| **Aegisdottir et al** | **rs2175484** | ***CSMD3*** | **T/C** | **24%** | **1.05** | **1.1×10<sup>−12</sup>** |
| This study | rs28482811 | *GPRC5B* | **C/T** | **15%** | **1.05** | **3.593 ×10<sup>-16</sup>** |
| **This study** | **rs1000400** | ***CADM1*** | **G/A** | **64%** | **0.96** | **1.14x10<sup>-14</sup>** |
| **Aegisdottir et al** | **rs1000400** | ***CADM1*** | **A/G** | **33%** | **1.05** | **1.6x10<sup>-11</sup>** |
| This study | rs778201 | *THSD7B* | C/G | 17% | 1.05 | 1.225 ×10<sup>-14</sup> |
| This study | rs2184841 | *PCDH9* | A/G | 52% | 0.97 | 2.992 ×10<sup>-14</sup> |
| ***This study*** | **rs1326592** | ***PKHD1*** | G/A | 79% | 1.04 | 3.291 ×10<sup>-14</sup> |
| ***Aegisdottir et al*** | **rs1326587** | ***PKHD1*** | T/C | 76% | 1.05 | 4.1 × 10<sup>−12</sup> |
| ***This study*** | **rs138695974** | ***GULP1*** | **G/A** | **18%** | **1.04** | **7.36x10<sup>-14</sup>** |
| **Aegisdottir et al** | **rs138695974** | ***GULP1*** | **G/A** | **18%** | **1.07** | **2.5×10<sup>−16</sup>** |
| This study | rs11965101 | *PRIM2* | C/T | 33% | 1.04 | 9.945 ×10<sup>-14</sup> |
| This study | rs113023591 | *PHF21B* | A/G | 7% | 1.06 | 4.205 ×10<sup>-13</sup> |
| This study | rs12185242 | *ZNF652* | C/A | 44% | 1.03 | 1.066 ×10<sup>-11</sup> |
| This study | rs78976946 | *SPATA17* | AG/A | 24% | 1.04 | 1.337 ×10<sup>-11</sup> |
| This study | rs290824 | *DPYD* | T/C | 80% | 0.96 | 1.84 ×10<sup>-11</sup> |
| This study | rs58807684 | *TOX3* | A/G | 26% | 0.97 | 2.239 ×10<sup>-11</sup> |
| This study | rs11736376 | *ANXA3* | G/A | 72% | 1.03 | 4.508 ×10<sup>-11</sup> |
| This study | rs7849174 | *MAPKAP1* | C/T | 63% | 1.03 | 6.885e ×10<sup>-11</sup> |
| This study | rs986696 | *XIRP2* | T/C | 17% | 1.04 | 9.362 ×10<sup>-11</sup> |
| This study | rs2441464 | *KIAA1841* | A/G | 54% | 0.97 | 1.157 ×10<sup>-10</sup> |
| **This study** | **rs61742858** | ***TTC30A*** | **T/G** | **20%** | **0.96** | **1.24x10<sup>-10</sup>** |
| **Aegisdottir et al** | **rs61742858** | ***TTC30A*** | **G/T** | **80%** | **1.05** | **3.3×10<sup>−10</sup>** |
| This study | rs6745079 | *ZEB2* | A/G | 73% | 0.97 | 1.473 ×10<sup>-10</sup> |
| This study | rs2880772 | *KHDRBS2* | G/A | 25% | 1.03 | 1.779 ×10<sup>-10</sup> |
| This study | rs9313378 | *TENM2* | T/C | 49% | 0.97 | 1.966 ×10<sup>-10</sup> |
| Aegisdottir et al | rs11195808 | *GPAM* | A/G | 89% | 1.08 | 3.0×10<sup>−10</sup> |
| This study | rs56020512 | *RP11-147C23.1* | A/T | 22% | 1.03 | 3.563 ×10<sup>-10</sup> |
| This study | rs7337183 | *PCDH9* | G/A | 49% | 0.97 | 4.738 ×10<sup>-10</sup> |
| This study | rs1969181 | *GNAO1* | G/A | 46% | 0.97 | 6.217 ×10<sup>-10</sup> |
| Aegisdottir et al | rs3800855 | *PTPRN2* | G/C | 14% | 1.06 | 1.0 × 10<sup>−09</sup> |
| This study | rs12714603 | *RAB5A* | A/C | 13% | 1.04 | 1.021 ×10<sup>-09</sup> |
| This study | rs147183488 | *SDK1* | A/G | 21% | 0.97 | 1.648 ×10<sup>-09</sup> |
| This study | rs12745662 | *ESRRG* | G/C | 67% | 1.03 | 1.785 ×10<sup>-09</sup> |
| This study | rs10860302 | *NEDD1* | A/T | 31% | 1.03 | 2.318 ×10<sup>-09</sup> |
| This study | rs1445535 | *CSMD3* | C/A | 12% | 1.04 | 2.433 ×10<sup>-09</sup> |
| This study | rs11633858 | *ONECUT1* | T/C | 70% | 0.97 | 2.691 ×10<sup>-09</sup> |
| This study | rs11664851 | *CDH2* | T/C | 49% | 0.97 | 3.087 ×10<sup>-09</sup> |
| This study | rs2826406 | *NA* | T/C | 38% | 1.03 | 3.965 ×10<sup>-09</sup> |
| This study | rs12761713 | *C1QL3* | A/G | 52% | 1.03 | 4.55 ×10<sup>-09</sup> |
| This study | rs580735 | *KCTD1* | T/C | 72% | 1.03 | 8.037 ×10<sup>-09</sup> |
| This study | rs12990968 | *NR4A2* | A/G | 58% | 0.97 | 1.209 ×10<sup>-08</sup> |
| This study | rs1807282 | *PAX8* | T/A | 21% | 1.03 | 1.253 ×10<sup>-08</sup> |
| This study | rs1324576 | *RNF144B* | T/C | 64% | 1.03 | 1.343 ×10<sup>-08</sup> |
| This study | rs34497347 | *PDGFD* | A/G | 19% | 0.97 | 1.448 ×10<sup>-08</sup> |
| **This study** | **rs117582546** | ***AGBL1*** | **A/G** | **7%** | **1.05** | **1.644 ×10<sup>-08</sup>** |
| **Aegisdottir et al** | **rs76812931** | ***AGBL1*** | **G/A** | **5%** | **1.10** | **3.3×10<sup>−10</sup>** |
| This study | rs784256 | *CCBE1* | A/G | 83% | 1.03 | 1.754×10<sup>-08</sup> |
| This study | rs34195779 | *LRRC7* | T/C | 25% | 0.97 | 1.884 ×10<sup>-08</sup> |
| This study | rs35810515 | *RAB33B* | T/G | 33% | 0.97 | 2.507 ×10<sup>-08</sup> |
| This study | rs62034548 | *CDH13* | G/A | 38% | 1.03 | 2.679 ×10<sup>-08</sup> |
| This study | rs446539 | *CNOT6L* | G/A | 75% | 0.97 | 3.246 ×10<sup>-08</sup> |
| This study | rs510970 | *NFIB* | C/T | 16% | 0.97 | 3.528 ×10<sup>-08</sup> |

The strongest association mapped to chromosome 2, where the lead intergenic variant rs12465214 lies near *ZNF804A* (P = 7.93 × 10^-74^, beta = −0.081) within a locus of 1,073 associated variants, consistent with previous studies of syncope. Many of the remaining loci harbor genes previously associated with cardiometabolic, sleep or neuropsychiatric traits, which we describe below.

#### Loci implicated in cardiovascular and autonomic function

Several loci identified genes previously implicated in cardiovascular physiology and autonomic control. The second strongest association mapped to chromosome 17 near *ANKFN1* (rs1548811, P = 4.13 × 10^-45^, beta = −0.066). A second, independent chromosome 17 locus mapped to *ZNF652*, a gene previously associated with ischemic heart disease and coronary artery disease^8^. We also observed an association at *BCL11A* (rs1442874, P = 3.13 × 10^-20^, beta = −0.043), where the lead variant has previously been associated with lower pulse rate and cardiovascular disease. *BCL11A* encodes a C2H2 zinc-finger protein involved in brain development and in the switch from fetal (γ) to adult (β) globin expression^9–11^.

Loci near *MCTP2*, associated with heart rate and blood pressure, and near *PKHD1*, associated with pulse rate and cardiovascular disease, also have known cardiovascular associations. Associations at *RNF220* and *GUCY1A2*, both previously linked to vascular or cardiac traits, further support a role for vascular regulation in susceptibility to syncope^12,13^.

#### Loci shared with sleep and circadian traits

Ten loci mapped to genes previously associated with circadian rhythm or sleep. These included a locus near *PAX8* (rs1807282, P = 1.25 × 10⁻⁸), a gene previously linked to circadian regulation and sleep duration, and loci near *ANXA3*, *GPRC5B*, *GNAO1* and *SDK1*, which have been implicated in daytime napping, insomnia and sleep duration^14,15^. These findings suggest that variation in sleep and circadian biology contributes to susceptibility to syncope.

#### Loci shared with neuropsychiatric and behavioral traits

Nine loci mapped to genes previously associated with neuropsychiatric phenotypes. The lead locus near *ZNF804A*, a gene widely implicated in psychiatric disorders, points to a neuronal component of syncope risk. We also observed signals near *SPATA17* and *PHF21B*; the latter has been linked to Alzheimer disease and major depressive disorder^16^. Variants in *THSD7B* have previously been associated with behavioral traits^17,18^, including smoking, alcohol consumption and post-traumatic stress disorder, suggesting a shared genetic architecture between syncope and neurobehavioral phenotypes.

#### Loci implicated in development and metabolism

Five loci harbor genes involved in developmental or metabolic pathways, including *PCDH20, MAML3, TENM2* and *C1QL3*, several of which have previously been associated with behavioral traits or metabolic regulation^19–21^. Notably, the chromosome 18 locus near *MC4R*, a melanocortin receptor gene involved in energy balance, pain regulation and neuroendocrine signaling, was among the strongest signals and has previously been associated with syncope and collapse^22,23^. Together, these single-locus findings indicate that genetic susceptibility to syncope overlaps with cardiovascular, neuropsychiatric and sleep traits (see **Table S1** for details).

### Fine-mapping and functional annotation

Fine-mapping with SuSiE (susieR) identified 1,623 variants across the 55 loci. After grouping by LD block and retaining variants with a posterior inclusion probability (PIP) > 0.20, 168 variants in 23 credible sets remained (**Table S2**).

To assess the regulatory potential of the lead variants, we annotated all 55 lead SNPs with RegulomeDB, which integrates chromatin accessibility, transcription factor binding, regulatory motifs, expression quantitative trait loci (eQTLs), chromatin accessibility QTLs (caQTLs) and other functional genomic data. The variant with the strongest regulatory evidence was rs446539 at 4p14, which was supported by eQTL and caQTL data, transcription factor binding, regulatory motif disruption, DNase footprinting and chromatin accessibility peaks, making it a strong candidate causal regulatory variant (**Table S3**).

We next tested whether the lead variants alter transcription factor binding sites, using SNP2TFBS. Fourteen variants were predicted to affect one or more binding sites (**Table S4**). Motif enrichment analysis identified USF2 (enrichment score = 31.75, P = 0.031) and USF1 (enrichment score = 31.41, P = 0.031) as the most strongly enriched transcription factors (**Table S5**). *USF* family transcription factors regulate circadian rhythms ^24^, metabolism, immune responses and cellular homeostasis^25^, and *USF2* has additional roles in embryonic development, brain function, iron metabolism and fertility^26^. Binding motifs for *FOXD1* (enrichment score = 21.47, P = 0.046) and *NHLH1* (enrichment score = 19.88, P = 0.049) were also enriched^27^. Together, these findings suggest that a subset of the associated variants may influence disease risk by altering transcription factor binding and downstream gene regulation.

We then examined the expression of *ZNF804A* in the Human Protein Atlas. *ZNF804A* is preferentially expressed in neural tissues and is classified as tissue-enhanced in the brain and retina. Within the brain, it is expressed across multiple regions without strong regional specificity, and at single-cell resolution it is detected in excitatory, inhibitory and other neuronal populations (Human Protein Atlas, ENSG00000170396). These data indicate that *ZNF804A* is broadly expressed in the human nervous system and support its involvement in neuronal processes relevant to syncope.

### Genetic correlations link syncope to psychiatric, pain and sleep traits

We next estimated genetic correlations between syncope and 46 sleep, neuropsychiatric and neurological traits (**Figure 2a** and **Tables S6–S7**), and between syncope and all 2,754 clinical endpoints available in FinnGen (**Table S8**). Syncope was genetically correlated with 17 sleep and neuropsychiatric traits after Bonferroni correction (P_Bon_ < 0.001). The strongest correlations were with depression (rg = 0.24, P_Bon_: 1.73 × 10^-21^), age of smoking initiation (rg = −0.25, P_Bon_: 1.09 × 10^-17^), anxiety disorder (rg = 0.30, P_Bon_: 3.63 × 10^-16^), mood instability (rg = 0.19, P_Bon_: 1.26 × 10^-10^), neuroticism (rg = 0.14, P_Bon_: 3.65 × 10^-08^), cigarettes per day (rg = 0.18, P_Bon_: 9.81 × 10^-07^), smoking cessation (rg = 0.18, P_Bon_ = 2.32 × 10^-06^), attention deficit and disruptive behavior (rg = 0.27, P_Bon_: 2.43 × 10^-06^) and post-traumatic stress disorder (PTSD; rg = 0.28, P_Bon_: 6.11 × 10^-05^). Among sleep traits, syncope was correlated with both short sleep (rg = 0.16, P_Bon_: 3.07 × 10^-06^) and long sleep (rg = 0.16, P_Bon_: 3.07 × 10^-06^).

**Figure 2.**
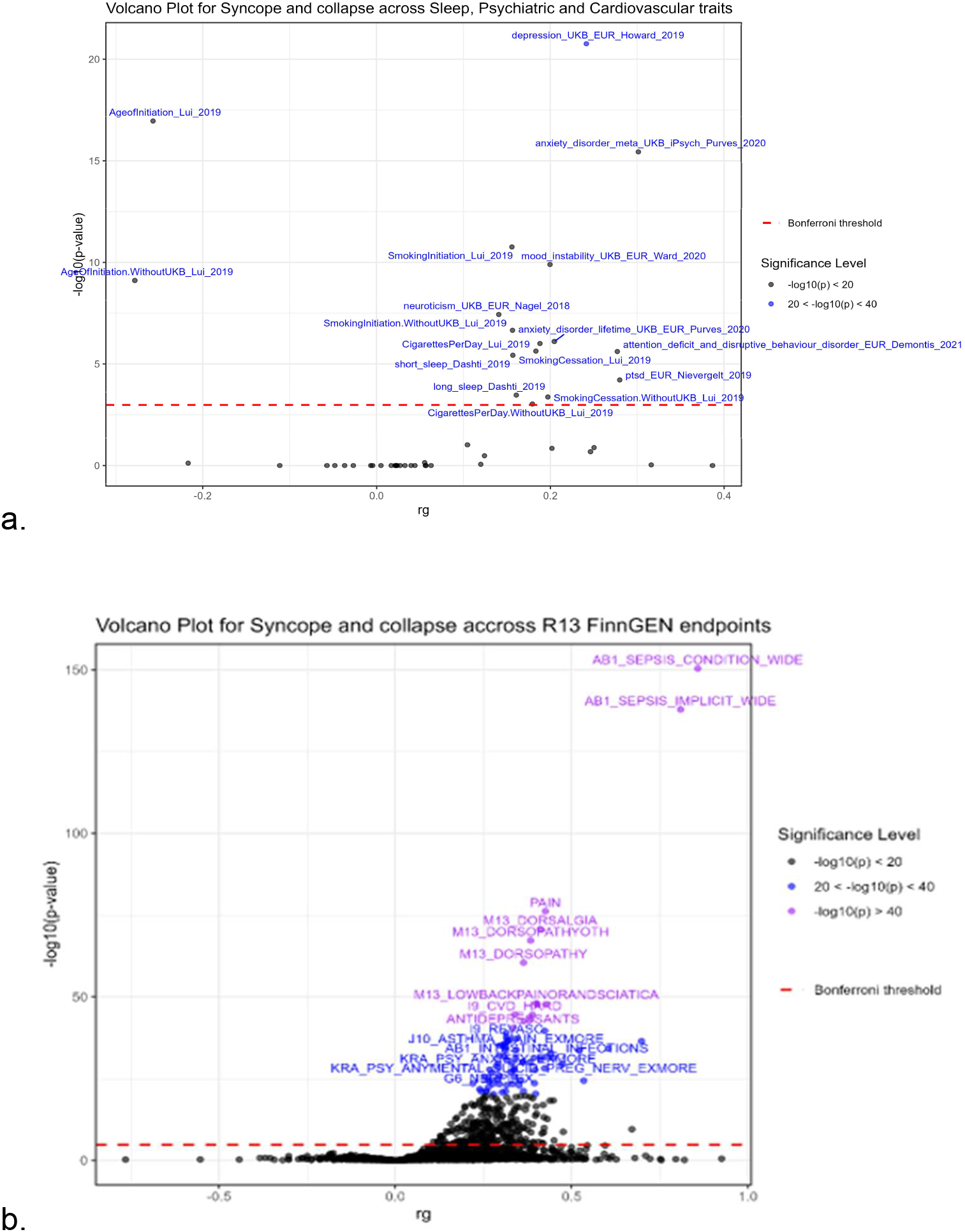
Genetic correlation performed for syncope and collapse using LDSC software and a) 46 selected summary statistics from sleep, psychiatric and neurodegenerative conditions; b) 2,754 R13 different FinnGEN endpoints. Dots are plotted along their genetic correlation coefficient and the significant association with other traits. Also, dots are colored according to their significance level. Bonferroni correction has been applied.

Across the FinnGen R13 endpoints, syncope showed nominal genetic correlations (P < 0.05) with 783 clinical traits, of which 229 remained significant after Bonferroni correction (PBon < 1.81 × 10⁻⁵; **Table S9** and **Figure 2b**). The most significant correlations were with sepsis (rg = 0.85, P_Bon_ = 8.80 × 10⁻¹⁴⁸) and pain (rg = 0.42, P_bon_ = 1.48 × 10⁻⁷³). Several musculoskeletal endpoints (FinnGen category M13) were also strongly correlated with syncope, including dorsalgia (rg = 0.41, P_Bon_ = 4.77 × 10⁻⁶⁸) and other dorsopathies.

Syncope was also genetically correlated with psychiatric endpoints, including antidepressant use (rg = 0.32, P_Bon_ = 6.65 × 10⁻³⁸), psychiatric disorders (rg = 0.29, P_Bon_ = 4.56 × 10⁻²⁷), anxiety (rg = 0.29, P_Bon_ = 9.54 × 10⁻²⁶) and depression (rg = 0.28, P_Bon_ = 3.56 × 10⁻²²).

Analgesic use, which reflects pain management, was also correlated with syncope, including paracetamol use (rg = 0.30, P_Bon_ = 3.26 × 10⁻²⁹) and codeine or tramadol use (rg = 0.34, P_Bon_ = 1.59 × 10⁻²⁸).

Consistent with the clinical presentation of syncope, we observed genetic correlations with cardiovascular endpoints, including cardiovascular disease (rg = 0.31, P_Bon_ = 2.73 × 10⁻³⁶) and chronic heart disease (rg = 0.30, P_Bon_ = 6.76 × 10⁻³³). Among sleep-related endpoints, insomnia remained significant after Bonferroni correction (rg = 0.21, P_Bon_ = 2.06 × 10⁻⁸). The largest correlation coefficients were observed for the two sepsis definitions (rg = 0.85, P_Bon=_ 8.80× 10^-148^ and rg = 0.80, P_Bon=_ 2.99× 10^-135^) and for hypotension (rg = 0.67, P_Bon_ = 7.12 × 10⁻⁷), indicating substantial shared genetic architecture with syncope.

Finally, syncope shared genetic liability with other pain conditions, including fibromyalgia (rg = 0.35, P_Bon_ = 7.96 × 10⁻⁷) and endometriosis (rg = 0.17, P_Bon_ = 1.55 × 10⁻⁵).

### Syncope heritability is enriched in brain regulatory annotations

To identify tissues in which syncope-associated variation may act, we performed stratified linkage disequilibrium score regression (sLDSC) using gene expression annotations for ten tissue categories: the central nervous system (CNS), kidney, adrenal/pancreas, skeletal muscle, gastrointestinal tract, cardiovascular, immune, liver, connective tissue/bone and other tissues (**Figure 3a**).

**Figure 3.**
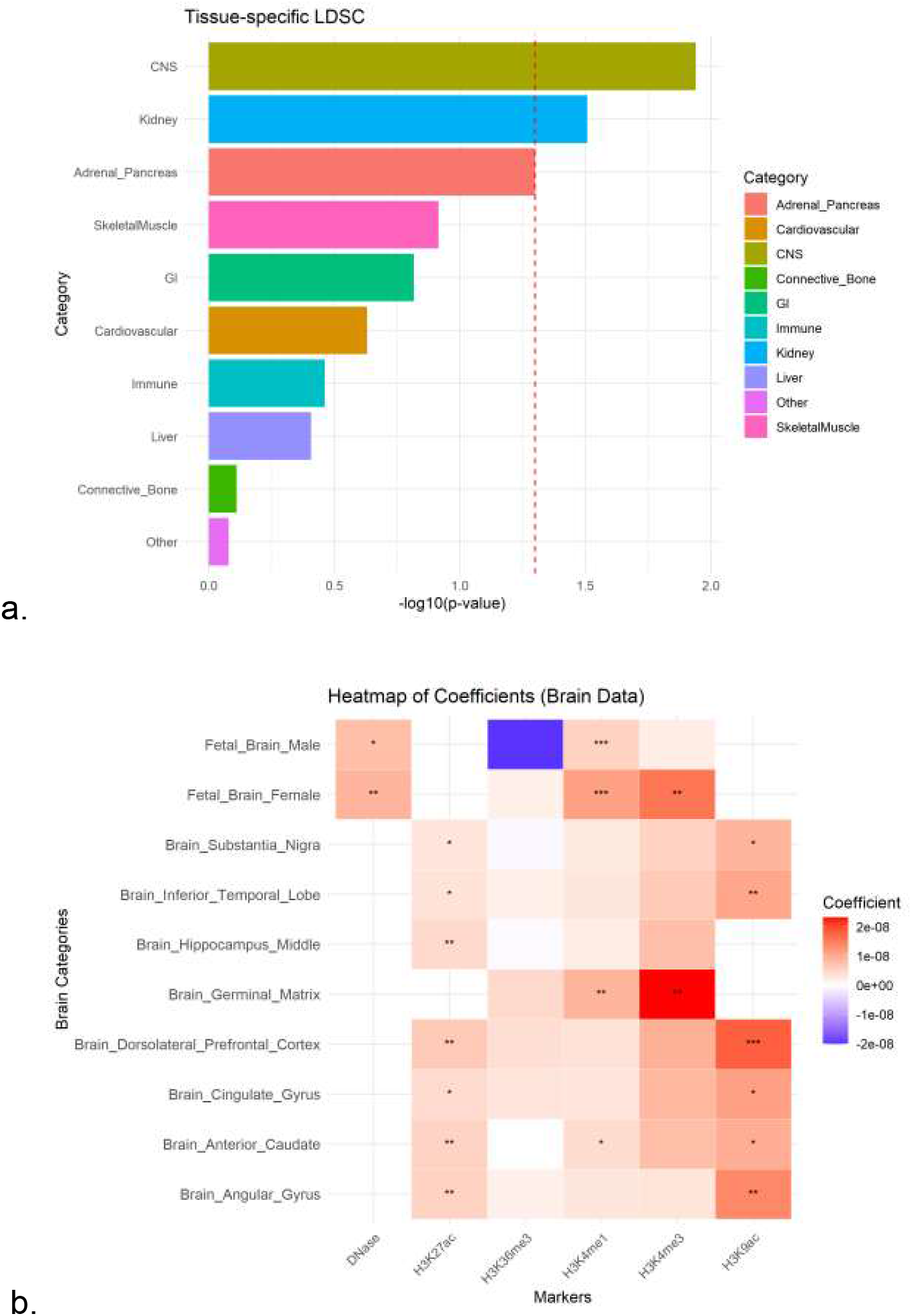
Tissue and cell-type enrichment of syncope heritability. a, Bar plot of stratified LD score regression (sLDSC) results for syncope and collapse using gene expression annotations for ten tissue categories: central nervous system (CNS), kidney, adrenal/pancreas, skeletal muscle, gastrointestinal tract (GI), cardiovascular, immune, liver, connective tissue/bone and other. The red dashed line indicates the nominal significance threshold. b, Heatmap of sLDSC results for CNS cell-type annotations. Asterisks indicate P < 0.05, P < 0.01 and P < 0.005; colors indicate the direction of the regression coefficient (beta).

Heritability was nominally enriched in the CNS (*P* = 0.0088) and, weaklier, in the kidney (*P* = 0.039), but neither enrichment remained significant after Bonferroni correction (**Table S10**).

To refine these findings, we performed cell-type-specific sLDSC across 489 cell types using five epigenomic annotations spanning nine tissues. Consistent with the tissue-level results, fetal brain annotations were significantly enriched after correction for multiple testing (adjusted P < 0.05; **Figure 3b** and **Table S11**), particularly for H3K4me1, a histone modification that marks enhancers. Together, these analyses suggest that syncope heritability may be enriched in regulatory elements active in the central nervous system.

### Colocalization with gene expression implicates PBX3

We next tested whether syncope association signals colocalize with cis-eQTLs, using a combined fine-mapping and colocalization framework. The SuSiE credible sets described above were used to define locus-specific regions, which we tested for colocalization with eQTLs from all GTEx v8 tissues. Posterior probabilities of a shared causal variant (PP.H4) varied widely, from near zero for most locus–gene–tissue combinations to more than 0.8 for a few. In total, 17 locus–gene–tissue combinations at five loci exceeded our predefined threshold (PP.H4 > 0.80; **Table 3** and **Figure 4**). The strongest and most consistent signal was at 9q33.3 (chr9:124,208,624–126,717,310), where the syncope association colocalized with *PBX3* expression in multiple tissues, including esophagus muscularis (PP.H4 = 0.982), tibial artery (PP.H4 = 0.956) and left ventricle (PP.H4 = 0.943). *PBX3* has been implicated in the control of breathing and in hypoventilation.^28^ A second, independent locus at 10p13 (chr10:14,854,549–16,509,768) colocalized with *RSU1* expression in the frontal cortex (BA9; PP.H4 = 0.845), implicating *RSU1* as a candidate effector gene in cortical tissue and suggesting brain region-specific regulation of syncope-associated variation.

**Figure 4.**
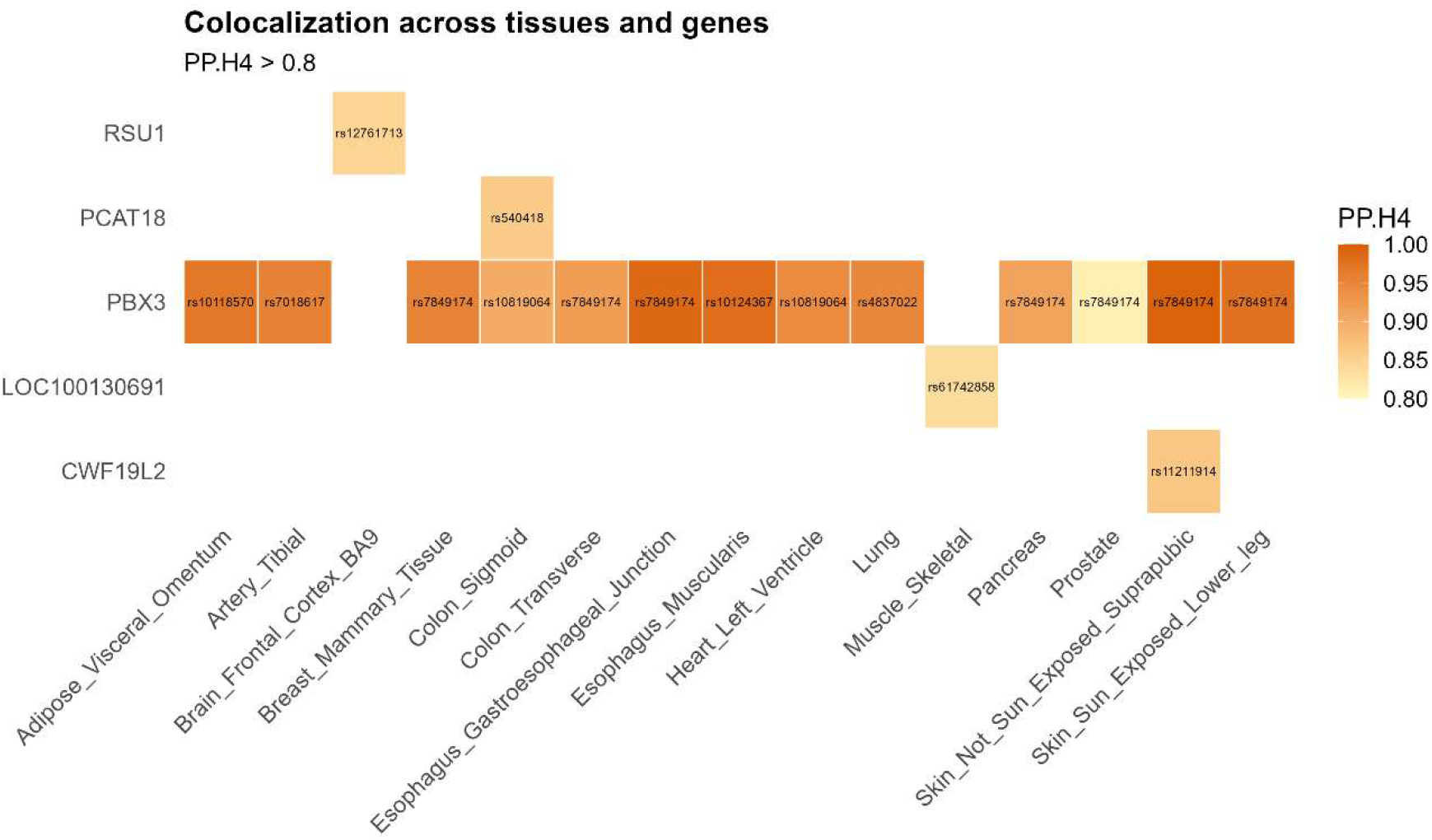
Colocalization of syncope association signals with gene expression. Heatmap of colocalization between the syncope and collapse meta-analysis and GTEx v8 eQTLs. Loci and their corresponding genes are shown on the x axis and GTEx tissues on the y axis; colors (green to yellow) indicate the posterior probability of a shared causal variant (PP.H4 > 0.80).

**Table 3.** Locus–gene–tissue combinations with evidence of colocalization (PP.H4 > 0.80) between syncope association signals and GTEx eQTLs.

| **Locus** | **Lead *cs* rsid** | **Tissue** | **Gene symbol** | **n.snps** | **PP.H4** |
|---|---|---|---|---|---|
| 9:124208624-126717310 | rs7849171:T:C | Skin Not Sun Exposed Suprapubic | PBX3 | 4148 | 0.9956 |
| 9:124208624-126717310 | rs7849171:T:C | Esophagus Gastroesophageal Junction | PBX3 | 4148 | 0.9874 |
| **9:124208624-126717310** | **rs7849171:T:C** | **Esophagus muscularis** | **PBX3** | **4148** | **0.9824** |
| 9:124208624-126717310 | rs7849171:T:C | Skin Sun Exposed Lower leg | PBX3 | 4148 | 0.9777 |
| 9:124208624-126717310 | rs7849171:T:C | Adipose Visceral Omentum | PBX3 | 4148 | 0.9685 |
| **9:124208624-126717310** | **rs7849171:T:C** | **Artery Tibial** | **PBX3** | **4148** | **0.9559** |
| 9:124208624-126717310 | rs7849171:T:C | Breast Mammary Tissue | PBX3 | 4148 | 0.9540 |
| 9:124208624-126717310 | rs7849171:T:C | Lung | PBX3 | 4148 | 0.9505 |
| **9:124208624-126717310** | **rs7849171:T:C** | **Heart left ventricle** | **PBX3** | **4148** | **0.9432** |
| 9:124208624-126717310 | rs7849171:T:C | Colon Transverse | PBX3 | 4148 | 0.9189 |
| 9:124208624-126717310 | rs7849171:T:C | Pancreas | PBX3 | 4148 | 0.9113 |
| 9:124208624-126717310 | rs7849171:T:C | Colon Sigmoid | PBX3 | 4148 | 0.8999 |
| 11:104558162-107179934 | rs11211914:G:A | Skin Not Sun Exposed Suprapubic | CWF19L2 | 1944 | 0.8647 |
| 18:25170857-26760097 | rs580735:C:T | Colon Sigmoid | U3 | 2685 | 0.8579 |
| **10:14854549-16509768** | **rs12761713:G:A** | **Brain frontal cortex BA9** | **RSU1** | **1602** | **0.8454** |
| **2:176559733-179341663** | **rs61742858:G:T** | **Muscle skeletal** | **AC074286.1** | **4798** | **0.8350** |
| 9:124208624-126717310 | rs7849171:T:C | Prostate | PBX3 | 4148 | 0.8108 |

In skeletal muscle, the 2q31.1–q31.2 locus (chr2:176,559,733–179,341,663) colocalized with expression of *AC074286.1* (PP.H4 = 0.835), suggesting that regulatory mechanisms in peripheral muscle may also contribute, although the function of this transcript is poorly characterized.

Overall, these results point to both tissue-shared and tissue-specific regulatory mechanisms underlying syncope susceptibility. *PBX3* was the most consistently colocalized gene, particularly in cardiovascular and muscular tissues, suggesting that it may be a key effector gene at the 9q33.3 locus. Colocalization results for all GTEx tissues are provided in **Table S12.**

As vascular dysfunction and altered regulation of vascular tone are thought to contribute to syncope, novel variants were screened for candidates that may mediate syncope by altering cardiovascular cell function in vascular endothelial or vascular smooth muscle cells. The screening identified *PCDH9, ZNF652, and PAX8 (Supplementary information).* In addition, we identified potential targets regulated by variants in vascular endothelial cells and *GPATCH2, STK39, PTBP2,* and *SDK1* in vascular smooth muscle cells (*Supplementary information*). *IKBIP* and *CDH13* were identified as candidates in both cell types. These genes are candidates for functional testing to investigate their mechanisms in syncope.

## DISCUSSION

In this GWAS meta-analysis of more than 2 million individuals of European ancestry, we identified 55 genomic risk loci for syncope and collapse, 39 of which have not been previously reported, and 168 fine-mapped candidate variants. These findings provide insight into the genetic basis of this common and complex condition. Many loci mapped in genes previously associated with cardiovascular, sleep, neurological or psychiatric traits, pointing to a pleiotropic genetic architecture that spans several physiological systems.

The strongest association was at the *ZNF804A* locus on chromosome 2, which has previously been implicated in syncope and collapse and in psychiatric disorders such as schizophrenia and bipolar disorder^7,29^. This overlap supports the hypothesis that syncope involves shared neurocardiovascular pathways. A second locus on chromosome 2, near *BCL11A*, has known roles in cardiovascular regulation and brain development and has been associated with pulse rate and cardiovascular disease^9,10,30^.

We also identified an association at *PCDH9*, a gene previously linked to neuroticism and proposed as a candidate in a gene network involved in bipolar disorder and schizophrenia^31^. Anxiety and depression are risk factors and potential treatment targets for vasovagal syncope^32^, and genetic correlations between syncope and depression and other psychiatric traits have been reported previously^7^. Stress and anxiety can trigger vagal responses that lower heart rate and blood pressure and lead to syncope. Together with our genetic correlation results, these observations support a shared genetic predisposition to syncope and psychiatric disorders.

The new loci and the genetic correlation results also link syncope to sleep. Loci near *PAX8*, a gene associated with circadian rhythm and sleep regulation, and near *GNAO1* on chromosome 16, previously associated with insomnia and sleep duration^33,34^, suggest shared biological mechanisms. Consistent with this, syncope was genetically correlated with insomnia, short and long sleep duration and, nominally, sleep apnea^35,36^. These overlapping associations point to a convergence of autonomic, cardiac and sleep-regulating pathways in syncope risk.

The strong genetic correlation between syncope and pain across FinnGen endpoints is consistent with the established role of pain as a trigger of vasovagal syncope^37^. In addition, we identified an association at the *MC4R* locus; *MC4R* regulates energy metabolism and pain. Genetic correlations with conditions that involve pain and altered autonomic regulation, such as fibromyalgia and migraine, further support shared biology between syncope and pain-related diseases^38,39^. Both fibromyalgia and endometriosis involve increased pain sensitivity and altered autonomic regulation, which may increase susceptibility to vasovagal syncope^40^.

Stratified LD score regression showed that syncope heritability was enriched in central nervous system annotations, particularly fetal brain enhancers, suggesting the involvement of brain regions that regulate autonomic responses. These results suggest that some genetic risk factors for syncope act directly in neural tissue, although the tissue-level enrichment did not survive correction for multiple testing.

Our colocalization analysis suggests that a subset of syncope loci act through tissue-specific regulation of gene expression. Concordant colocalization with *PBX3* in arterial, cardiac and muscular tissues suggests that the 9q33.3 locus may influence syncope susceptibility through *PBX3* expression in cardiovascular and smooth muscle tissue. By contrast, colocalization with *RSU1* in the frontal cortex points to a central nervous system mechanism. Similarly, skeletal muscle-specific colocalization at 2q31 suggests a possible peripheral component mediated by *AC074286.1*, although this transcript is poorly characterized and requires experimental validation.

In silico annotation with RegulomeDB, SNP2TFBS and the Human Protein Atlas further supports a regulatory contribution to syncope susceptibility. The lead variant rs446539 at 4p14 showed extensive evidence of regulatory activity across multiple functional genomic datasets, consistent with non-coding variants influencing disease risk through gene expression and chromatin accessibility rather than through changes in protein sequence. The enrichment of USF1 and USF2 binding motifs is of interest because members of the USF family regulate circadian biology, metabolic homeostasis and neuronal gene expression^24^.

USF1 interacts with core circadian pathways and modulates CLOCK:BMAL1-dependent transcription, and both USF1 and USF2 participate in activity-dependent transcriptional programs in neurons^24^. Given the central role of autonomic and neurocardiovascular regulation in vasovagal syncope, perturbation of transcriptional networks involved in neuronal homeostasis is a plausible mechanism linking genetic variation to syncope^41^. Indeed, autonomic dysfunction is increasingly recognized as a key component of syncope pathophysiology. The prioritization of *ZNF804A* is further supported by its enriched expression in neural tissues and by previous studies identifying it as a regulator of neurodevelopment, neuronal migration, neurite outgrowth, dendritic spine maintenance and synaptic function^42–44^.

Genetic variation in *ZNF804A* has repeatedly been associated with neuropsychiatric and neurodevelopmental phenotypes, underscoring its importance for brain function^45^. Collectively, these findings support a model in which regulatory variation affecting *ZNF804A* and related transcriptional networks contributes to syncope susceptibility, although experimental studies are needed to establish causal mechanisms.

Our study presents some limitations. First, despite the large sample size, all participants were of European ancestry, which may limit the generalizability of our findings to other populations; replication in diverse cohorts, such as the All of Us Research Program, is ongoing. Second, annotation tools rely on existing reference datasets and may miss context-specific regulatory effects or rare variants not captured by GWAS. Third, although 39 of the 55 loci have not been previously reported, functional validation is needed to establish the underlying biological mechanisms, for example through experimental perturbation of the candidate genes prioritized here. Taken together, our results highlight the polygenic and pleiotropic nature of syncope and collapse. The overlap with cardiovascular, psychiatric, sleep and pain-related traits support the view that syncope is a multifactorial condition rooted in neurocardiovascular regulation. These insights may inform future mechanistic studies and approaches to risk stratification.

In conclusion, this study substantially increases the number of known syncope loci and links syncope genetically to sleep, psychiatric and cardiovascular traits. These findings highlight the value of interdisciplinary approaches to syncope and provide a foundation for future studies that integrate functional genomics, multi-omics data and gene-environment interactions to elucidate the biological mechanisms of this common condition.

## Materials and Methods

### Study design and participants

We performed a GWAS meta-analysis^46^ of six cohorts of European genetic ancestry: the Estonian Biobank, FinnGen, the Million Veteran Program, deCODE Genetics, the Copenhagen Hospital Biobank Cardiovascular Study/Danish Blood Donor Study (CHB-CVS/DBDS) and UK Biobank.

### GWAS with Estonian Biobank data

Syncope cases were defined by ICD-10 code R55 (n = 10,985), and participants without this diagnosis were used as controls (n = 194,180), giving a total of 205,165 participants. Analyses were restricted to individuals of European ancestry. All EstBB participants were genotyped at the Core Genotyping Lab of the Institute of Genomics, University of Tartu, using the Illumina Global Screening Array (versions 1, 2 or 3), and PLINK files were created with Illumina GenomeStudio v2.0.4. Individuals were excluded if their call rate was < 95%, if their heterozygosity deviated by more than 3 s.d. from the mean, or if sex inferred from X-chromosome heterozygosity did not match the recorded sex^47^. Before imputation, variants were excluded if they had a call rate < 95%, a Hardy–Weinberg equilibrium P < 1 × 10⁻⁴ (autosomal variants only) or a minor allele frequency < 1%. Variant positions were lifted over from build 37 to build 38 using Picard. Phasing was performed with Beagle v5.4^48^. Imputation was performed with Beagle v5.4 (beagle.22Jul22.46e.jar) using default settings, a population-specific reference panel of 2,695 whole-genome sequences and the standard Beagle hg38 recombination maps; the dataset was split into 5,000 batches. Samples of non-European ancestry were removed on the basis of principal component analysis. Duplicates and monozygotic twins were identified with KING 2.2.7^49^, and one sample from each pair was removed. Association analysis was performed for all variants with an INFO score > 0.4 using the additive model in REGENIE v3.0.3 with standard binary-trait settings^50^, adjusting for current age or age at death, age², sex and ten principal components.

### GWAS with FinnGen data

FinnGen is a large public–private biobank research project that combines genome-wide genotype data from Finnish biobanks with longitudinal health data from nationwide electronic health and administrative registers. These registers provide comprehensive information on hospital and outpatient diagnoses, medication use, medical procedures and causes of death, enabling the definition of a wide range of disease and health-related endpoints.^51^

We performed a case–control GWAS of syncope using FinnGen data freeze 12 (R12). Cases were defined by ICD-10 code R55 or primary-care ICPC code A06 and had at least one recorded syncope event; controls had none. The analysis included 29,093 cases and 491,033 controls and was adjusted for age, sex, genotyping batch and the first ten principal components, using the REGENIE-based FinnGen pipeline (https://github.com/FINNGEN/regenie-pipelines/).^50^

### Publicly available summary statistics for syncope and collapse (R55)

To increase statistical power, we included two sets of publicly available summary statistics.

First, we used summary statistics from the Million Veteran Program (MVP; phenotype Phe_788) for 423,912 participants (35,325 cases and 388,587 controls). Second, we used summary statistics from the meta-analysis of syncope and collapse by Aegisdottir et al. ^7^, which included 946,861 participants (56,071 cases and 890,790 controls) from deCODE, UK Biobank and CHB-CVS/DBDS (https://www.decode.com/summarydata).

### Meta-analysis

We performed a GWAS meta-analysis of the six contributing cohorts (N = 2,096,064; 131,474 cases and 1,964,590 controls).

We first harmonized all summary statistics to the same reference genome and then performed the meta-analysis with METAL (version released on 2011-03-25)^52^, applying the inverse-variance weighting approach (SCHEME STDERR). For cohorts that did not report effect sizes (beta), we calculated beta as the logarithm of the odds ratio.

We restricted analyses to autosomal variants with an imputation score > 0.7 and a minor allele frequency > 0.01 that were present in all four sets of summary statistics. The final meta-analysis included 7,593,933 variants. Genomic control (λ) and genomic controls standardized for 1000 cases and 1000 controls (λ_1000_) has been calculated.

### Variant annotation and gene prioritization

Variant annotation and gene prioritization were performed with FUMA GWAS^53^ (accessed 6 January 2026).

The meta-analysis summary statistics were lifted over to hg19 with LiftOver and analysed in FUMA GWAS with default settings: lead SNPs were required to reach genome-wide significance, independent significant SNPs were defined using an r² threshold of 0.6, the 1000 Genomes Phase 3 EUR panel was used as the LD reference, and LD blocks within 250 kb of each other were merged into a single locus. We performed positional mapping (maximum distance 10 kb), eQTL mapping (all available tissues), chromatin interaction mapping and MAGMA analysis, using GTEx v8 and BrainSpan as reference datasets. FUMA identified 55 genomic risk loci (**Table S1)**, containing 72 lead SNPs, 214 independent significant SNPs and 7,608 candidate GWAS-tagged SNPs, and mapped 368 genes.

Mapped genes were analysed with GENE2FUNC, using all genes as background and Ensembl v102. Differentially expressed gene (DEG) analysis was performed with GTEx v8 and BrainSpan, with Benjamini–Hochberg false discovery rate (FDR) correction for multiple testing.

Lead variants were also mapped to transcription factor binding sites with SNP2TFBS (accessed 5 February 2026), which uses the JASPAR database of transcription factor binding profiles^54^. Functional annotation was also performed with RegulomeDB v2.2^55^ (accessed 5 February 2026). The Human Protein Atlas (HPA) database (https://www.proteinatlas.org/; accessed 6 June 2026) was used to characterize the expression of candidate genes at syncope-associated loci^56^. We examined tissue-level, brain-regional and single-cell RNA expression, with particular attention to neuronal populations, including excitatory and inhibitory neurons. Preferential expression of *ZNF804A* in neural tissues and neuronal cells was considered supporting evidence for its prioritization as the candidate gene at the 2q32.1 locus.

### Fine-mapping

The meta-analysis summary statistics were fine-mapped with the *susieR* package^57^. Genome-wide significant variants were selected, and an LD matrix was computed from a European-ancestry UK Biobank reference panel. Fine-mapping was performed with the susie_rss() function^58^.

Credible sets were grouped by LD block, and variants with a posterior inclusion probability (PIP) > 0.20 were retained. This approach identified lead variants with strong statistical support.

### Genetic correlation with selected traits

To estimate the genetic overlap between syncope and other complex traits, we used linkage disequilibrium score regression (LDSC)^59^.

For genetic correlation analyses, we used the HapMap 3 SNP list and the European LD scores provided with the software. We tested genetic correlations between syncope and 46 traits selected for their relevance to syncope and potential biological overlap, comprising 18 sleep traits and 28 psychiatric traits. Sources of the publicly available GWAS summary statistics are listed in Table S6.

For each trait, munged summary statistics were analysed with LDSC using default settings to estimate the genetic correlation (rg) and its P value. Genetic correlations were considered significant at a Bonferroni-corrected P value threshold.

Results were visualized as volcano plots in R v.4.4.1 with the ggplot2 package ^60^, with each trait plotted by its genetic correlation coefficient (x axis) and the −log_10_ of its P value (y axis).

#### Genetic correlation with FinnGen R13 endpoints

We also estimated genetic correlations between syncope and all 2,754 FinnGen R13 endpoints with LDSC, to explore shared genetic architecture with a wide range of diseases. The meta-analysis summary statistics were munged and restricted to rsID, chromosome, position, P value and Z-score. SNP heritability and genetic correlations between syncope and collapse and each endpoint were estimated on this reduced set of variants. Results were visualized as a volcano plot in R v4.3.3.

##### Tissue- and cell-type-specific stratified LDSC

To identify tissues and cell types involved in the genetic architecture of syncope, we performed stratified LD score regression (sLDSC), which tests for enrichment of SNP heritability in tissue- and cell-type-specific annotations.^61^ At the tissue level, we used gene expression annotations for ten tissue categories: CNS, kidney, adrenal/pancreas, skeletal muscle, gastrointestinal tract (GI), cardiovascular, immune, liver, connective tissue/bone and other. At the cell-type level, we analysed 489 cell-type annotations from these tissues, including epigenomic annotations for CNS tissues and cell types.

sLDSC was run with stratified settings and default parameters, and significance was assessed from the enrichment estimates and *P*-values for each annotation.

Results were plotted in R with the *ggplot2* package ^60^, and *P*-values were Bonferroni-corrected.

### Colocalization

To test whether the same variants underlie both the syncope association and cis-eQTL signals, we performed Bayesian colocalization. For each SuSiE credible set, we defined the genomic region from the corresponding LD block boundaries and extracted overlapping variants from the GWAS summary statistics and GTEx v8 eQTL data. Colocalization was tested with the *coloc* R package, which evaluates five mutually exclusive hypotheses about whether association signals are shared or distinct between traits^62^. The posterior probability of hypothesis 4 (PP.H4) indicates a shared causal variant for syncope and gene expression. Analyses were performed with tissue-specific GTEx v8 data for all the available tissues, including artery (n = 3), heart (n = 2), whole blood, brain (n = 12), tibial nerve and muscularis. Only loci with at least 50 variants shared between datasets after quality control (allele alignment, missingness and variance consistency) were analyzed. For each locus-gene-tissue combination, we report the posterior probabilities for all hypotheses, and we compared the top colocalizing SNP of each signal with the lead GWAS and fine-mapped variants. Colocalization results with PP.H4 > 0.80 were visualized as a heatmap with the g*gplot2* R package.

### Functional prioritization analysis with ATAC-seq and AlphaGenome

Candidate genes for cardiovascular functional follow-up were prioritized separately for vascular endothelial and vascular smooth muscle cells (Figure 5).

**Figure 5.**
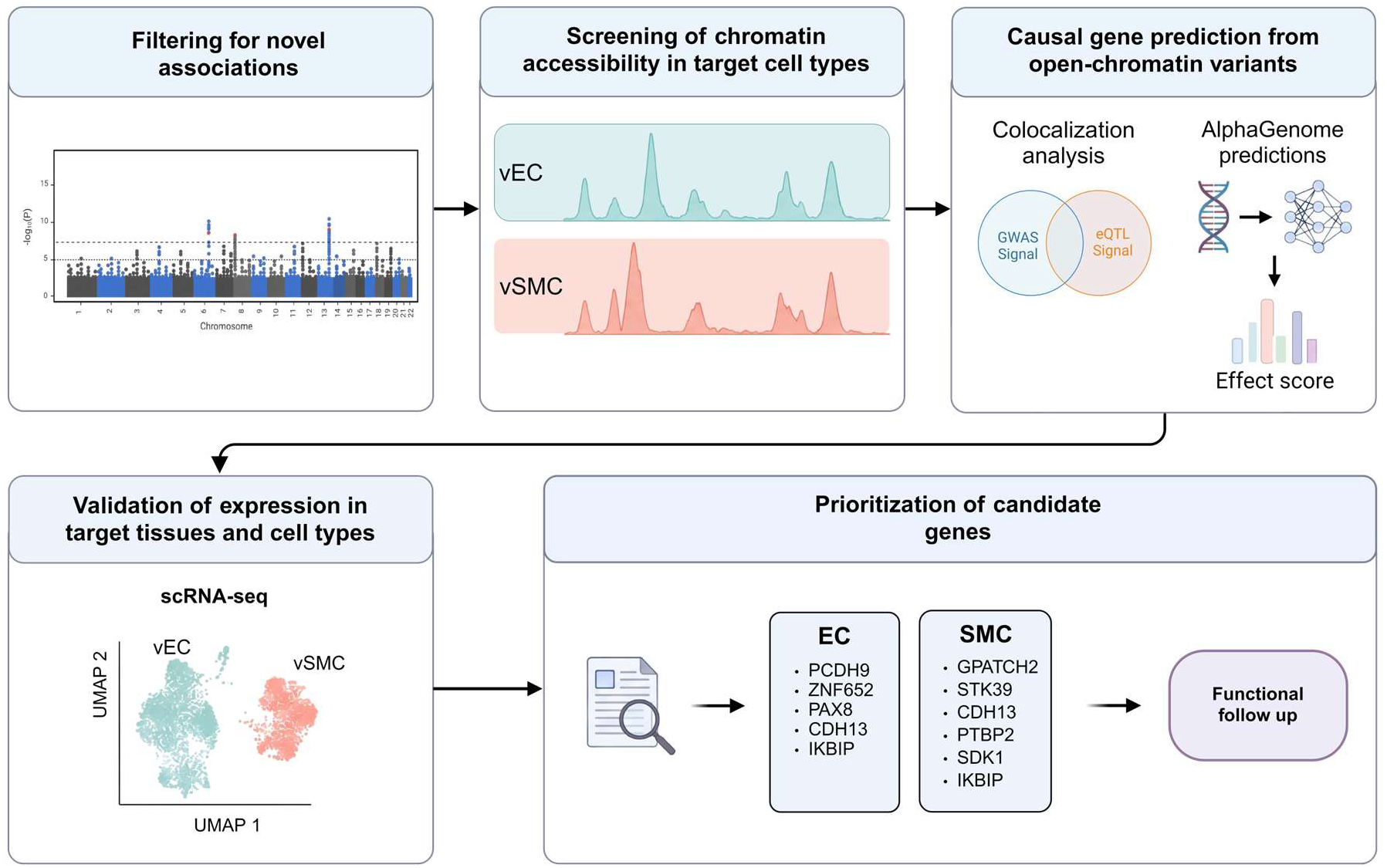
Workflow for prioritizing candidate genes for functional follow-up in endothelial and smooth muscle cells. Created in BioRender. Huhdanpaa, S. (2026) https://BioRender.com/fvzt0ic

First, we assessed chromatin accessibility at the 39 novel loci using cell-type-specific ATAC-seq data. For endothelial cells, we calculated the mean peak signal in a ±250-bp window around each variant across 15 endothelial cell samples from male and female donors (**Supplementary Figure 1**), derived from aorta, brain microvasculature, coronary artery, dermal microvasculature and tibial artery.^63,64^ Peak signals were log-transformed and Z-score normalized, with a score of −10 representing no signal. Variants with a mean score of −1.26 or greater were taken forward for causal gene prediction.

We applied the same approach to vascular smooth muscle cells, using an ATAC-seq dataset of two primary human coronary artery smooth muscle cell samples (TQ Ref, **Supplementary Figure 2**)^65,66^. Variants with a mean normalized signal of 1.01 or greater were considered active in vascular smooth muscle cells and taken forward for causal gene prediction.

Next, we predicted the functional effects of the active endothelial and smooth muscle cell variants using AlphaGenome (accessed 22 April 2026), a deep-learning model that predicts the effects of variants on gene expression^67^. Each score represents the predicted change in a gene’s expression in a given tissue caused by the variant, normalized to the distribution of effect scores for common variants. We retained predictions for cardiovascular GTEx v8 tissues and, for each active variant, selected protein-coding genes with an absolute normalized effect score of 0.53 or greater for RNA-seq, splice-site usage or splice-junction predictions.

In parallel, genes whose expression colocalized with the active novel variants (PP.H4 > 0.8) and that were also predicted by AlphaGenome were included as additional candidates.

Finally, we assessed the expression of each candidate gene in its target cell type using cardiovascular single-cell RNA-seq data from the HPA database (https://www.proteinatlas.org/; accessed 10 November 2026). Genes expressed at 40 or more normalized counts per million in vascular endothelial or vascular smooth muscle cells, in either cardiac or vascular samples, were retained. From these, final candidates for functional follow-up were selected separately for each cell type on the basis of the literature, prioritizing variants with strong associations and genes shared between the two cell types.

## Supporting information

SupplementaryFigures_Syncopeandcollapse

SupplementaryTables_Syncopeandcollapse

## Data Availability

The meta-analysis GWAS summary statistics generated in this paper are available at https://pheweb.ollilalab.org/phenotypes/SYNCOPE_META.

## Ethics

The Estonian Biobank is a volunteer-based biobank with 212,948 adult participants in the current data freeze^68^. All biobank participants have signed a broad informed consent form and information on ICD-10 codes is obtained via regular linking with the national Health Insurance Fund and other relevant databases, with majority of the electronic health records having been collected since 2004^69^. The activities are regulated by the Human Genes Research Act, which was adopted in 2000 specifically for the operations of EstBB. Individual level data analysis in EstBB was carried out under ethical approval 1.1-12/624 from the Estonian Committee on Bioethics and Human Research (Estonian Ministry of Social Affairs), using data according to release application 6-7/GI/27500 from the Estonian Biobank.

Study subjects in FinnGen provided informed consent for biobank research, based on the Finnish Biobank Act. Alternatively, separate research cohorts, collected prior the Finnish Biobank Act came into effect (in September 2013) and the start of FinnGen (August 2017), were collected based on study-specific consents and later transferred to the Finnish biobanks after approval by Fimea (Finnish Medicines Agency), the National Supervisory Authority for Welfare and Health. Recruitment protocols followed the biobank protocols approved by Fimea. The Coordinating Ethics Committee of the Hospital District of Helsinki and Uusimaa (HUS) statement number for the FinnGen study is Nr HUS/990/2017.^51^

The FinnGen study is approved by Finnish Institute for Health and Welfare (permit numbers: THL/2031/6.02.00/2017, THL/1101/5.05.00/2017, THL/341/6.02.00/2018, THL/2222/6.02.00/2018, THL/283/6.02.00/2019, THL/1721/5.05.00/2019 and THL/1524/5.05.00/2020), digital and population data service agency (permit numbers: VRK43431/2017-3, VRK/6909/2018-3, VRK/4415/2019-3), the Social Insurance Institution (permit numbers: KELA 58/522/2017, KELA 131/522/2018, KELA 70/522/2019, KELA 98/522/2019, KELA 134/522/2019, KELA 138/522/2019, KELA 2/522/2020, KELA 16/522/2020), Findata permit numbers THL/2364/14.02/2020, THL/4055/14.06.00/2020, THL/3433/14.06.00/2020, THL/4432/14.06/2020, THL/5189/14.06/2020, THL/5894/14.06.00/2020, THL/6619/14.06.00/2020, THL/209/14.06.00/2021, THL/688/14.06.00/2021, THL/1284/14.06.00/2021, THL/1965/14.06.00/2021, THL/5546/14.02.00/2020, THL/2658/14.06.00/2021, THL/4235/14.06.00/2021, Statistics Finland (permit numbers: TK-53-1041-17 and TK/143/07.03.00/2020 (earlier TK-53-90-20) TK/1735/07.03.00/2021, TK/3112/07.03.00/2021) and Finnish Registry for Kidney Diseases permission/extract from the meeting minutes on 4th July 2019.

The Biobank Access Decisions for FinnGen samples and data utilized in FinnGen Data Freeze 12 include: THL Biobank BB2017_55, BB2017_111, BB2018_19, BB_2018_34, BB_2018_67, BB2018_71, BB2019_7, BB2019_8, BB2019_26, BB2020_1, BB2021_65, Finnish Red Cross Blood Service Biobank 7.12.2017, Helsinki Biobank HUS/359/2017, HUS/248/2020, HUS/430/2021 §28, §29, HUS/150/2022 §12, §13, §14, §15, §16, §17, §18, §23, §58, §59, HUS/128/2023 §18, Auria Biobank AB17-5154 and amendment #1 (August 17 2020) and amendments BB_2021-0140, BB_2021-0156 (August 26 2021, Feb 2 2022), BB_2021-0169, BB_2021-0179, BB_2021-0161, AB20-5926 and amendment #1 (April 23 2020) and it’s modifications (September 22 2021), BB_2022-0262, BB_2022-0256, Biobank Borealis of Northern Finland_2017_1013, 2021_5010, 2021_5010 amendment, 2021_5018, 2021_5018 amendment, 2021_5015, 2021_5015 amendment, 2021_5015 amendment_2, 2021_5023, 2021_5023 amendment, 2021_5023 amendment_2, 2021_5017, 2021_5017 amendment, 2022_6001, 2022_6001 amendment, 2022_6006 amendment, 2022_6006 amendment, 2022_6006 amendment_2, BB22-0067, 2022_0262, 2022_0262 amendment, Biobank of Eastern Finland 1186/2018 and amendment 22§/2020, 53§/2021, 13§/2022, 14§/2022, 15§/2022, 27§/2022, 28§/2022, 29§/2022, 33§/2022, 35§/2022, 36§/2022, 37§/2022, 39§/2022, 7§/2023, 32§/2023, 33§/2023, 34§/2023, 35§/2023, 36§/2023, 37§/2023, 38§/2023, 39§/2023, 40§/2023, 41§/2023, Finnish Clinical Biobank Tampere MH0004 and amendments (21.02.2020 and 06.10.2020), BB2021-0140 8§/2021, 9§/2021, §9/2022, §10/2022, §12/2022, 13§/2022, §20/2022, §21/2022, §22/2022, §23/2022, 28§/2022, 29§/2022, 30§/2022, 31§/2022, 32§/2022, 38§/2022, 40§/2022, 42§/2022, 1§/2023, Central Finland Biobank 1-2017, BB_2021-0161, BB_2021-0169, BB_2021-0179, BB_2021-0170, BB_2022-0256, BB_2022-0262, BB22-0067, decision allowing to continue data processing until 31st August 2024 for projects: BB_2021-0179, BB22-0067,BB_2022-0262, BB_2021-0170, BB_2021-0164, BB_2021-0161, and BB_2021-0169, and Terveystalo Biobank STB 2018001 and amendment 25th August 2020, Finnish Hematological Registry and Clinical Biobank decision 18th June 2021, Arctic biobank P0844: ARC_2021_1001.

## Data and code availability

Based on National and European regulations (GDPR) access to individual-level sensitive health data must be approved by national authorities for specific research projects and for specifically listed and approved researchers. The health data used and generated in FinnGen are provided by the National Health Register Authorities including Finnish Institute of Health and Welfare, Statistics Finland, KELA, Digital and Population Data Services Agency and approved, either by the individual authorities or by the Finnish Data Authority, Findata, for purposes of FinnGen project. Therefore, the project cannot grant access to individual-level data to others. Any researcher can apply for the health register data from the <u>Finnish Data Authority Findata</u> and for individual-level genotype data from Finnish biobanks via the <u>Fingenious portal</u> hosted by the <u>Finnish Biobank Cooperative FINBB</u>.

The GWAS summary statistics from the meta-analysis for syncope and collapse (including deCODE, UK Biobank and CHB-CVS/DBDS) were publicly available at https://www.decode.com/summarydata. Publicly available FinnGen release 12 (R12) summary statistics will be available through the FinnGen results portal (https://r12.finngen.fi) and data download services. The meta-analysis GWAS summary statistics generated in this paper are available at https://pheweb.ollilalab.org/phenotypes/SYNCOPE_META.

FinnGen Regenie and LDSC pipelines are publicly available through the FinnGen GitHub organization (https://github.com/FINNGEN). Pipelines used to generate GWAScatalog-labelled manhattan plot, LDSC and s-LDSC plots, colocalization are available upon requests.

## AI use disclosure

Claude (Anthropic) was used to assist with proofreading and language editing, formatting of supplementary materials, and refinement and updating of analysis code. All AI-assisted modifications were reviewed by the authors, and the authors take full responsibility for the accuracy and integrity of the final manuscript and analyses.

## Acknowledgements and fundings

We want to acknowledge the participants of the Estonian Biobank for their contributions. The Estonian Genome Center analyses were partially carried out in the High-Performance Computing Center, University of Tartu. The Estonian Biobank Research Team was responsible for data collection, genotyping, quality control and imputation and consisted of Andres Metspalu, Mait Metspalu, Lili Milani, Reedik Mägi, Mari Nelis, Tõnu Esko and Georgi Hudjashov. The work of the Estonian Genome Center, University of Tartu was funded by Estonian Research Council Grants PRG1291 and Roadmap II project number TT17, by University of Tartu Development Fund bridging grant PLTGIARENG24.

We want also to acknowledge the participants and investigators of the FinnGen study. The FinnGen project is funded by two grants from Business Finland (HUS 4685/31/2016 and UH 4386/31/2016) and the following industry partners: AbbVie Inc., Alnylam Pharmaceuticals, Inc., AstraZeneca UK Ltd, Bayer AG, Biogen MA Inc., Boehringer Ingelheim International GmbH, Bristol Myers Squibb Inc. (and Celgene Corporation & Celgene International II Sàrl), Genentech Inc., GlaxoSmithKline Intellectual Property Development Ltd., Johnson&Johnson Innovative Medicine Inc., Maze Therapeutics Inc., Merck Sharp & Dohme LCC, Novartis AG, Pfizer Inc. and Sanofi US Services Inc. Following biobanks are acknowledged for delivering biobank samples to FinnGen: Auria Biobank (https://www.auria.fi/biopankki/en/), THL Biobank (https://thl.fi/en/our-services/thl-biobank1), Helsinki Biobank (https://www.helsinginbiopankki.fi/en/front-page), Biobank Borealis of Northern Finland (https://oys.fi/en/front-page/for-researchers/biobank-borealis-of-northern-finland/), Finnish Clinical Biobank Tampere (https://www.pirha.fi/web/english/for-professionals/finnish-clinical-biobank-tampere), Biobank of Eastern Finland (https://www.ita-suomenbiopankki.fi/?lang=en), Central Finland Biobank (https://www.hyvaks.fi/sairaala-nova/biopankki), Finnish Red Cross Blood Service Biobank (https://www.veripalvelu.fi/en/biobank/). Terveystalo Biobank and Arctic Biobank (https://www.oulu.fi/en/university/faculties-and-units/faculty-medicine/northern-finland-birth-cohorts-and-arctic-biobank). All Finnish Biobanks are members of BBMRI.fi infrastructure (https://www.bbmri-eric.eu/national-nodes/finland/). Finnish Biobank Cooperative -FINBB (https://finbb.fi/) is the coordinator of BBMRI-ERIC operations in Finland. The Finnish biobank data can be accessed through the Fingenious® services (https://site.fingenious.fi/en/) managed by FINBB.

## Author Contributions

F.M.: involved in conceptualization of the study, data analysis (alignment, meta-analysis GWAS and post-GWAS analyses), interpretation of the results, manuscript writing, review and editing; H.H.: FinnGen GWAS analysis, interpretation of the results, manuscript writing, review and editing; S.H. and M.R.: conceptualization, results interpretation and analyses of functional ATAC-seq data. R.E. and L.U.: post-GWAS analyses troubleshooting and manuscript writing and editing. J.V.: fine-mapping analysis, results interpretation and manuscript writing. Y.H: process and compilation of the endothelial ATAC dataset, manuscript writing, review and editing. FinnGen: data collection, genotyping, quality control and imputation, manuscript review and editing; Estonian Biobank Research Team (A.M., L.M., T.E., R.M., M.M., M.N., G.H.): data collection, genotyping, quality control and imputation; E.A.: Estonian Biobank GWAS, interpretation of results, manuscript writing and editing. R.S.: project conceptualization, results interpretation, manuscript editing; M.B. and S.S.: involved in meta-analysis GWAS troubleshooting support, manuscript revision and editing. H.M.O.: conceptualization of the project, results interpretation, data analysis support and manuscript writing and editing.

## List of Supplementary Information

**Table S1.** The 55 lead SNPs for each genomic loci, along with their chromosome and genomic position, *P*-value, effect, the corresponding function, the nearest gene and the traits category already associated with this locus is reported.

**Table S2.** Detailed results from the finemapping performed with the SuSiE method.

**Table S3.** Detailed results from the RegulomeDB analysis.

**Table S4.** Detailed results from the SNP2TFBS analysis.

**Table S5.** Detailed results of the enrichment score for each motif found in SNP2TFBS software.

**Table S6.** List of the traits and the reference publication for the traits used to perform the genetic correlation with sleep, cardiovascular and psychiatric traits.

**Table S7.** Detailed results of the genetic correlation between syncope and 48 selected sleep, cardiovascular and psychiatric traits.

**Table S8.** Genetic correlation analysis results performed between syncope and the 2,754 R13 FinnGen endpoints.

**Table S9.** Bonferroni adjusted genetic correlation analysis results performed between syncope and the R13 FinnGen endpoints (n=229).

**Table S10.** Results from sLDSC performed accross ten different tissue types

**Table S11.** Detailed results from sLDSC analyses performed across syncope and methylation patterns in different cell-types.

**Table S12.** Detailed results from colocalization analysis between syncope meta-analysis GWAS summary statistics and GTEx V8 eQTLs datasets.

**Table S13.** FinnGen authors banner

**Table S14.** Estonian Biobank Research Team

**Supplementary Figure 1. a.** Heatmap representing mean ATAC-seq peak signal across 15 samples. Sample names are displayed on the x-axis and novel SNPs are displayed on the y-axis. Mean peak scores within a ±1kb window around each SNP are represented as a tiled matrix with red corresponding to higher peak signal and blue corresponding to lower peak signal. **b.** regional signal plot representing mean ATAC-seq peak signal across 15 endothelial samples. Mean peak scores for 100bp bins across samples are displayed as histograms for each novel SNP in which the distance from each SNP is displayed on the x-axis within an 8000bp window and mean normalized ATAC-seq Z score is displayed on the y-axis. SNP location is marked with a center line.

**Supplementary Figure 2.** Regional signal plot representing mean ATAC-seq peak signal across 2 smooth muscle cell samples. Mean peak scores for 200bp bins across samples are displayed as histograms for each novel SNP in which the distance from each SNP is displayed on the x-axis within a 4000bp window and mean normalized ATAC signal is displayed on the y-axis. SNP location is marked with a center line.

