## SupplementaryFigures_Syncopeandcollapse for "Genome-wide meta-analysis of syncope in over two million individuals implicates cardiovascular, sleep and neuropsychiatric pathways"

### Supplementary Figure 1. Chromatin Accessibility in Endothelial Cells

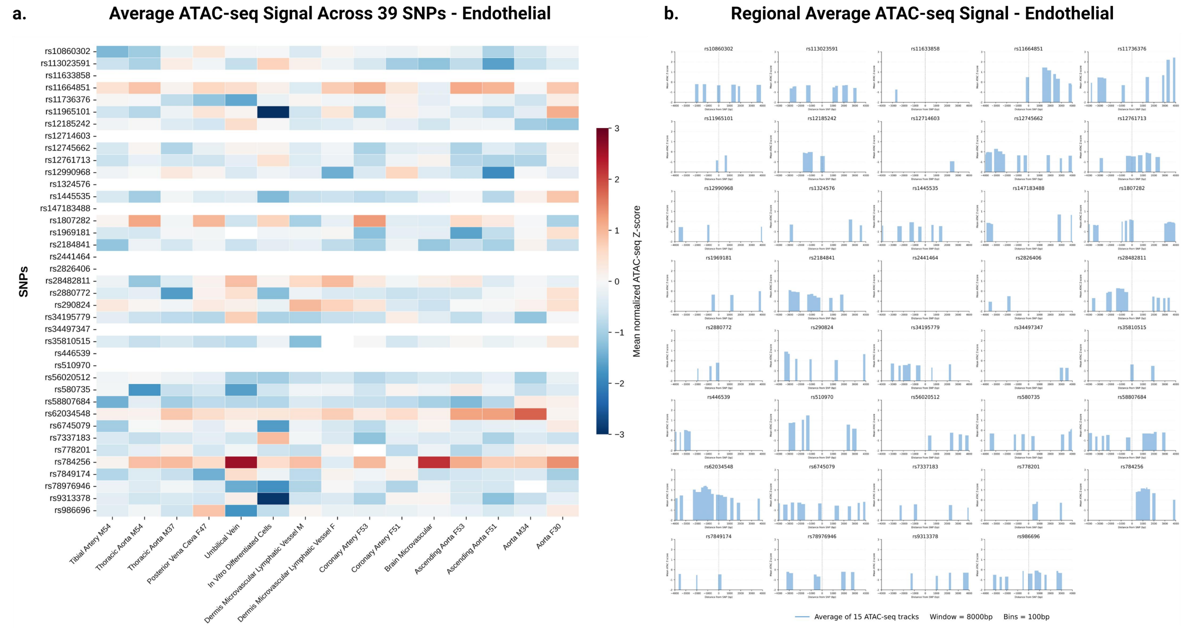


**Figure 1. a.** Heatmap representing mean ATAC-seq peak signal across 15 samples. Sample names are displayed on the x-axis and novel SNPs are displayed on the y-axis. Mean peak scores within a ±1kb window around each SNP are represented as a tiled matrix with red corresponding to higher peak signal and blue corresponding to lower peak signal. **b.** Regional signal plot representing mean ATAC-seq peak signal across 15 endothelial samples. Mean peak scores for 100bp bins across samples are displayed as histograms for each novel SNP in which the distance from each SNP is displayed on the x-axis within an 8000bp window and mean normalized ATAC-seq Z score is displayed on the y-axis. SNP location is marked with a center line.

### Supplementary Figure 2. Chromatin Accessibility in Smooth Muscle Cells

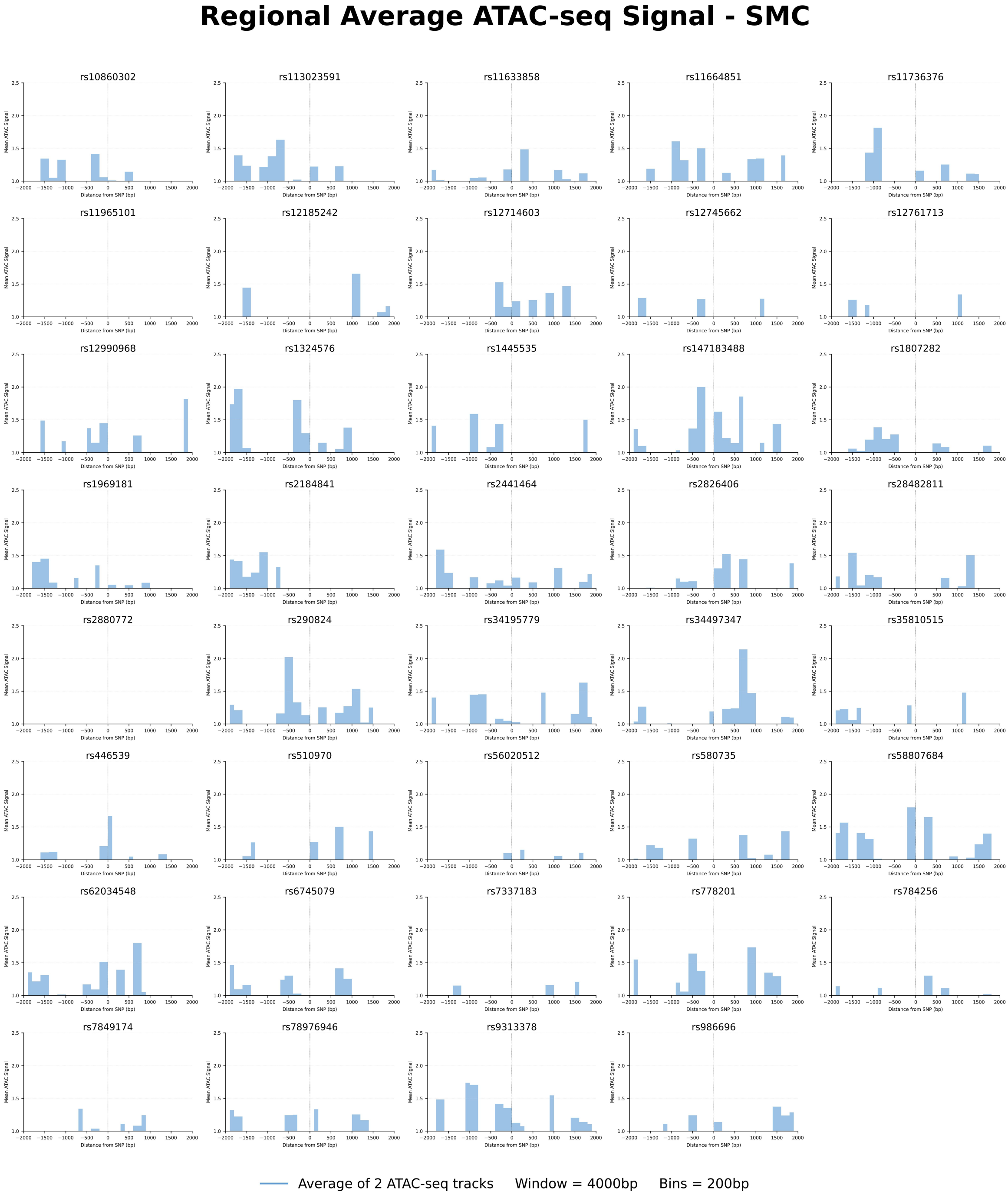



**Supplementary Figure 2.** Regional signal plot representing mean ATAC-seq peak signal across 2 smooth muscle cell samples. Mean peak scores for 200bp bins across samples are displayed as histograms for each novel SNP in which the distance from each SNP is displayed on the x-axis within an 4000bp window and mean normalized ATAC signal is displayed on the y-axis. SNP location is marked with a center line.
